# Tracking Antihypertensive Treatment Response using Cuffless Blood Pressure Measurement Without Individual Calibration

**DOI:** 10.64898/2026.12.15.26370506

**Authors:** Akitoshi Hara, Atsushi Hirayama, Kosuke Shimizu, Hirotaka Nagashima, Taisuke Ueno, Shin Teshirogi, Sho Miki, Satoshi Baba, Taku Fujimoto, Kazuyuki Hongyo, Hiroshi Koriyama, Yoichi Takami, Yoshio Iwashima, Hiromi Rakugi, Ryo Kawasaki, Koichi Yamamoto

## Abstract

**Background:** Clinical application of cuffless wearable blood pressure (BP) devices requires accuracy sufficient to assess antihypertensive treatment response. To date, no cuffless device operating without individual cuff-based calibration has been shown to accurately track treatment-induced BP lowering.

**Objective:** To determine whether Alysis-001, a cuffless BP estimation algorithm using a wrist-worn device without individual cuff-based calibration, tracks treatment-induced BP changes in accordance with the European Society of Hypertension (ESH) recommendations.

**Methods:** This prospective, two-centre validation study was conducted from March to May 2026, with a 5-week antihypertensive treatment period. Eighty treatment-naive adults with hypertension (screening systolic BP, 140-159 mmHg) were enrolled. Participants were randomly assigned to receive amlodipine (5 mg/day) or indapamide (2 mg/day) for 5 weeks. BP was measured before and after treatment using the cuffless device, dual-observer auscultation, and 24-hour ambulatory BP monitoring (ABPM). The primary outcome was tracking error, defined as device-estimated minus auscultatory change in BP. Prespecified accuracy criteria were a mean tracking error within ±5 mmHg, an SD ≤8 mmHg, and a Pearson correlation coefficient (r) ≥0.70. The primary analysis required ≥3 measurement pairs per visit with interobserver differences ≤4 mmHg for both systolic and diastolic BP.

**Results:** Of 78 treated participants, 71 had paired measurements at both visits, and 53 (mean ± SD age, 57.4 ± 7.7 years; 16 women [30.2%]) met the primary analysis requirements. Mean ± SD auscultatory BP changes were −17.0 ± 14.6 mmHg for systolic BP and −10.4 ± 9.2 mmHg for diastolic BP. Mean ± SD tracking errors were 0.66 ± 4.12 mmHg for systolic BP (r = 0.96) and 0.29 ± 3.70 mmHg for diastolic BP (r = 0.92), meeting all prespecified criteria. Among all 71 participants, the corresponding tracking errors were 1.73 ± 6.77 and 0.33 ± 5.41 mmHg, respectively. Systolic BP tracking errors were −0.17 ± 4.47 mmHg in the amlodipine group and 1.46 ± 3.67 mmHg in the indapamide group. Among 52 participants with valid ABPM recordings, the 24-hour systolic and diastolic BP tracking errors were −0.26 ± 2.67 and −0.01 ± 2.14 mmHg, respectively.

**Conclusions:** In adults with untreated hypertension, a cuffless BP estimation algorithm without individual cuff-based calibration accurately tracked BP reductions induced by a calcium channel blocker or a diuretic, meeting prespecified accuracy criteria against reference auscultation and showing close agreement with ABPM. These findings support the feasibility of cuffless BP monitoring to assess responses to antihypertensive treatment.

**Trial Registration:** Japan Registry of Clinical Trials Identifier: jRCTs051250220

## Introduction

Hypertension affects approximately 1.4 billion adults worldwide and is a major risk factor for myocardial infarction, heart failure, and stroke.^1^ Antihypertensive therapy is a cornerstone of hypertension management and reduces the risk of cardiovascular events.^2–4^ Recent clinical trials have demonstrated that intensive blood pressure (BP) lowering, compared with standard BP control, provides greater cardiovascular protection and improves clinical outcomes.^5–7^ Accurate evaluation of treatment-induced BP changes is therefore essential for determining whether antihypertensive therapy has achieved its intended effect.

BP is conventionally measured using cuff-based auscultatory or oscillometric methods. Office and home BP measurements are commonly used to evaluate the efficacy of antihypertensive treatment, whereas ambulatory BP monitoring (ABPM) provides additional information on daytime and nighttime BP patterns that are relevant to cardiovascular risk.^8,9^ However, cuff-based measurements are intermittent, and repeated cuff inflation may cause discomfort and disturb sleep. Wearable cuffless devices requiring no individual cuff-based calibration could enable less burdensome and more frequent BP monitoring over prolonged periods,^10,11^ potentially providing more detailed information on temporal BP patterns and their day-to-day variability.^10,12^ For such devices to be clinically useful, they must accurately track treatment-induced BP changes.

However, agreement with conventional measurements cannot be assumed for cuffless devices. Previous studies have reported limitations in the accuracy of specific cuffless devices, including difficulties in tracking treatment-related or post-calibration BP changes and systematic differences from ABPM during nighttime measurements.^13,14^ Scientific statements and reviews therefore emphasise the need for rigorous, device-specific validation.^11,15,16^ A further concern is whether apparent accuracy reflects information contained in the physiological signals themselves or dependence on individual cuff-based calibration.^17^

To address these issues, the European Society of Hypertension (ESH) has proposed six validation tests for cuffless BP devices: the Static, Device Position, Treatment, Awake/Asleep, Exercise, and Recalibration Tests.^18^ The Treatment Test evaluates the ability of a device to track BP changes after antihypertensive therapy is initiated or intensified, using dual-observer auscultation as the reference method. Importantly, the test requires evaluation with both a diuretic and a long-acting dihydropyridine calcium channel blocker.^18^ These drug classes lower BP through different mechanisms and may exert different effects on the physiological signals used for cuffless BP estimation. Thus, the Treatment Test assesses whether BP changes can be accurately tracked during antihypertensive treatments with distinct mechanisms of action.

Alysis-001 (Arblet Inc.) is a cuffless BP estimation algorithm that estimates absolute BP from signals acquired by a wrist-worn device without individual cuff-based calibration. Age, height, and body weight are used as auxiliary inputs. Previous studies demonstrated agreement between Alysis-001 and ABPM in tracking awake-to-asleep BP changes^19^ and showed that Alysis-001 met the ESH Static Test criteria for absolute BP accuracy against dual-observer auscultation at rest (Shimizu et al., under revision). In the present study, we evaluated the ability of Alysis-001 to track treatment-induced BP changes in participants randomised to two antihypertensive drugs with distinct mechanisms of action. Dual-observer auscultation served as the primary reference, and ABPM provided a complementary assessment of changes in 24-hour, awake, and asleep mean BP.

## Methods

### Study design

This prospective, two-centre, open-label, measurement-accuracy study with randomised assignment to two antihypertensive treatments was conducted at the University of Osaka Hospital and Tokyo Center Clinic, Japan, from March to May 2026. The study was registered in the Japan Registry of Clinical Trials (jRCTs051250220). The protocol was approved by the Certified Review Board of the University of Osaka Hospital (approval number 25023; February 6, 2026) and Tokyo Center Clinic (approval date: February 9, 2026). The study was conducted in accordance with the Declaration of Helsinki, and written informed consent was obtained before enrollment.

### Participants

We enrolled 80 treatment-naive outpatients aged 18–79 years with newly diagnosed hypertension. Inclusion criteria were screening systolic blood pressure (SBP) of 140 to 159 mmHg, wrist circumference of 135 to 195 mm on either side to permit use of the wearable device, and upper-arm circumference of 18 to 38 cm for conventional cuff-based blood pressure measurement.

Exclusion criteria were office SBP outside the eligible range; antihypertensive medication use; inability to visit the clinic independently; pregnancy, breastfeeding, or possible pregnancy; hypersensitivity to dihydropyridine calcium channel blockers or thiazide-type diuretics; uncontrolled diabetes mellitus; hepatic dysfunction; renal dysfunction with an estimated glomerular filtration rate below 30 mL/min/1.73 m^2^; New York Heart Association class III or IV heart failure; chronic arrhythmia; previous stroke; diagnosed white-coat hypertension; shift work including night shifts; wrist wounds, burns, surface irregularities, or dark pigmentation; a vascular shunt; metal allergy, or inability to wear the device appropriately.

### Study visits and treatment allocation

Participants provided informed consent and underwent eligibility assessment at Visit 1. At Visit 2, office BP was measured at rest using Alysis-001 and the auscultatory reference method before initiation of antihypertensive treatment. Participants were then fitted with the wearable device and a reference ABPM device for concurrent ambulatory monitoring.

Participants were randomly assigned in a 1:1 ratio to amlodipine or indapamide once daily, and treatment was initiated at Visit 3. After the planned 5-week treatment period, participants underwent post-treatment office and ambulatory assessments at Visit 4 using the same measurement procedures as at baseline. Devices were returned at Visit 5. The 5-week interval was chosen to allow assessment of an established antihypertensive response. The overall study design is illustrated in Figure 1A.

**Figure 1.**
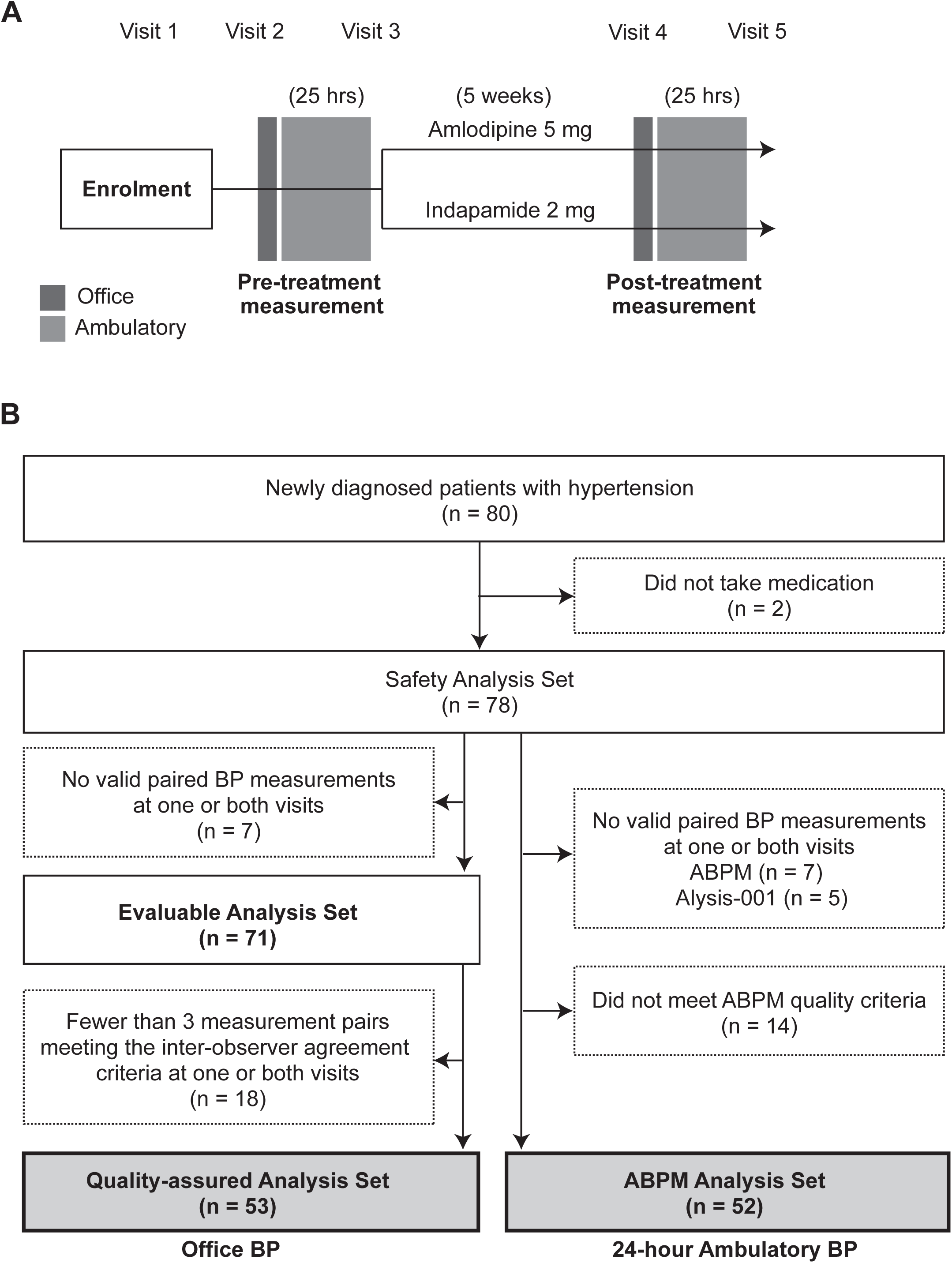
Study schedule and participant flow. **A.** Participants with newly diagnosed hypertension underwent paird office blood pressure (BP) measurements using auscultation and Alysis-001 before treatment. For ambulatory monitoring, BP was measured simultaneously using ambulatory blood pressure monitoring (ABPM) and Alysis-001 for 25 hours, with the first hour excluded from analysis as an acclimatisation period. Participants received antihypertensive medication for 5 weeks, after which the same measurement procedures were repeated. **B.** The Safety Analysis Set was defined as participants who received at least one dose of the study medication. For office BP measurements, the Evaluable Analysis Set (EAS) was defined as participants with at least one evaluable paired BP measurement at both baseline and post-treatment. The Quality-assured Analysis Set (QAS) was defined as participants in the EAS with at least three valid measurement pairs meeting the prespecified interobserver agreement criterion at each visit, and the QAS was used for the primary endpoint analysis. For ABPM analysis, the ABPM Analysis Set was defined as participants with valid recordings at both baseline and post-treatment that met the prespecified ABPM quality criteria.

### Antihypertensive treatment

In accordance with the ESH Treatment Test recommendations,^18^ participants were randomly assigned to receive either amlodipine 5 mg once daily, a long-acting dihydropyridine calcium channel blocker, or indapamide 2 mg once daily, a thiazide-like diuretic. Both drug classes are specified in the ESH Treatment Test to evaluate cuffless BP measurement performance during antihypertensive treatment with different mechanisms of action. Treatment was administered for 5 weeks, after which BP measurements were repeated using the same procedures as at baseline.

### BP measurement procedures

#### Cuffless BP monitoring system

Cuffless BP measurements were obtained using a wrist-worn Alysis Wear device (Arblet Inc., Tokyo, Japan) in conjunction with the Alysis-001 algorithm, which is approved as Software as a Medical Device (SaMD) by the Japanese Pharmaceuticals and Medical Devices Agency (Approval no. 30600BZX00212000). Prior to each measurement session, the battery level of the device was verified to ensure adequate operation throughout the measurement period.

#### Office BP measurement: Alysis-001 and auscultatory reference methods

A conventional upper-arm cuff was placed on the left arm, while Alysis Wear devices were worn on both wrists. After 5 minutes of seated rest, two observers simultaneously measured reference BP during cuff deflation using a dual-head stethoscope and a mercury-free sphygmomanometer (UM-102; A&D, Japan). Alysis-001 estimates were acquired immediately after cuff deflation, during the rest phase of each cycle. Only estimates from the left-wrist device were analysed. Each observer was blinded to the other observer’s readings and to the Alysis-001 estimates. Both observers were experienced nurses trained in auscultatory BP measurement and had participated in our previous validation studies (Shimizu et al., under revision). Each cycle lasted 180 seconds, and seven consecutive cycles were performed. The mean of the two observers’ readings was used as the cycle-level reference BP. For each measurement method, the visit-level BP was calculated as the mean of the values from the last two valid measurement pairs. The sphygmomanometer was calibrated before the start of the study by an independent third-party organisation, the Japan Quality Assurance Organization, using traceable reference standards. The same inspection was performed after study completion to confirm that the expanded uncertainty had not changed.

#### Ambulatory BP measurement: Alysis-001 and ABPM

Ambulatory reference measurements were obtained using the validated oscillometric ABPM device (TM-2441; A&D, Japan).^20^ The reference cuff was fitted on the left upper arm, and an Alysis Wear device was worn on the left wrist. The reference ABPM device was programmed to measure BP every 30 minutes over 25 hours. Alysis-001 estimates were obtained at 1-minute intervals. To reduce the influence of the initial alerting reaction, the first hour was discarded, and the subsequent 24-hour period was analysed. Awake and asleep periods were defined according to bedtime and wake-up times recorded by participants in their diaries. For comparison with ABPM, all valid Alysis-001 estimates within each 30-minute interval were averaged to obtain a representative BP value for that interval. For each measurement method, mean BP values for the 24-hour, awake, and asleep periods were calculated by averaging all valid 30-minute BP values within the respective periods.

### Device description

#### Alysis-001 algorithm

The technical specifications of Alysis Wear and the Alysis-001 BP estimation algorithm have been described in detail in our previous study.^19^ Alysis Wear acquires photoplethysmographic, electrical, and inertial signals from the wrist, which are processed using the Alysis-001 algorithm to estimate systolic and diastolic BP based on pulse-wave-derived features, with age, height, and weight as auxiliary inputs. Alysis-001 does not require individual cuff-based calibration and is classified as a Type 3 cuffless BP device under the ESH classification, defined as an automated wearable device with demographic calibration and a non-heart-level sensor.

The algorithm was developed and trained using independent datasets comprising 953 seated-rest recordings and 150 treadmill-walking recordings, with no overlap between the training datasets and the participants in the present study. Reference BP in these datasets was measured using conventional cuff-based methods, as previously described.^19^ Alysis-001 uses a fixed algorithm without adaptive or continuous retraining. Neither the device hardware nor the BP estimation algorithm was modified for the present study, and no data from the present study were used for retraining.

#### Data extraction strategy

Signals recorded by Alysis Wear were uploaded to a cloud server via either a personal computer or a smartphone application. Each recording was first screened for completeness, and periods with missing signals were excluded. The remaining data were then assessed for analysability.

Within each 10-second window, segments corresponding to pulse waveforms were detected from the photoplethysmography (PPG) signal, and each segment was classified as resting or non-resting according to motion intensity derived from the accelerometer and gyroscope signals during that segment. The motion-intensity criterion was the same as in the previous study.^19^ Consequently, all segments accepted under the previous approach were also accepted under the present approach, and a brief movement excluded only the affected segments rather than the entire window. This allowed resting pulse waveforms within partially active windows to be used for estimation.

BP was then estimated by Alysis-001 from the segments judged analysable, using the same algorithm as in the previous study;^19^ only the selection of analysable segments differed. The extraction rules were applied automatically and identically to all recordings.

#### Data management and blinding

To ensure data integrity and minimise potential bias, data collection, processing, and analysis were conducted under prespecified blinding procedures. All data were processed using de-identified study identifiers, and the data flows are illustrated in Supplementary Figure 1.

Reference office BP measurements were performed by two observers, who were research staff members at Tokyo Center Clinic or the University of Osaka Hospital. They were blinded to each other’s BP readings, BP values estimated by Alysis-001, and treatment allocation. Reference office BP data were recorded in the electronic case report forms (eCRFs) at each site. The eCRF data were transferred directly to an independent statistician at the Division of Public Health, the University of Osaka. Alysis-001 raw signal data were automatically processed by the algorithm, and the BP estimates were obtained from the device-generated systolic and diastolic values in the corresponding device output files. The BP estimation team was involved only in downloading the data and remained blinded to the reference BP values and participant linkage information.

For the 24-hour ambulatory assessment, reference ambulatory BP was obtained from the original A&D ABPM files. Ambulatory Alysis-001 BP data were downloaded by hospital staff using the application. These files were transferred separately to the statistician.

The statistician subsequently matched participant identifiers across the datasets and performed all statistical analyses. This procedure prevented the BP estimation team from accessing reference BP values during BP estimation and maintained separation between BP estimation and subsequent statistical analysis.

#### Definition of analysis sets

The safety analysis set (SAS) comprised participants who received at least one dose of antihypertensive medication. To ensure the reliability of reference BP measurements, measurement availability and quality criteria were prespecified. The evaluable analysis set (EAS) for office measurements comprised participants with at least one evaluable paired measurement, with reference readings from both observers and corresponding Alysis-001 values available, at both baseline and post-treatment, irrespective of inter-observer agreement. For the quality-assured analysis set (QAS), a measurement pair was considered valid if the absolute differences between the two observers were ≤4 mmHg for both SBP and DBP, in accordance with the Universal Standard.^21^ The QAS comprised participants in the EAS with at least three paired measurements meeting this criterion among the seven measurement cycles at each visit.

For comparison with ABPM, a valid recording was defined as having at least 25 valid measurements during the awake period and at least 12 valid measurements during the asleep period, with at least one valid measurement every 2 hours. Participants with valid recordings at both baseline and post-treatment were included in the ABPM analysis set. These criteria were prespecified based on recommendations that more stringent quality criteria may be applied to ABPM recordings for research purposes than for clinical use^22–24^ and were consistent with those used in our previous study.^19^ The ABPM analysis set was defined separately from the office BP analysis sets.

#### Primary outcome and acceptability criteria

The primary outcome was the agreement between Alysis-001 and dual-observer auscultation in treatment-induced changes in SBP and DBP (ΔSBP and ΔDBP). BP change was defined as post-treatment minus pre-treatment BP. For each participant, the tracking error was calculated as the BP change estimated by Alysis-001 minus the corresponding change measured by dual-observer auscultation (ΔBP_Alysis_ − ΔBP_ref_).

Acceptable agreement was prespecified as an absolute value of the mean tracking error (|mean[ΔBP_Alysis_ − ΔBP_ref_]|) of ≤5 mmHg, an SD of the tracking errors of ≤8 mmHg, and a Pearson correlation coefficient between Alysis-001 and reference BP changes of ≥0.70, for both SBP and DBP. The absolute value of the mean tracking error represents the absolute value of the mean signed difference and is distinct from the mean absolute error. All three criteria were required to be met for both SBP and DBP.

#### Secondary outcomes

Office secondary outcomes included agreement in absolute SBP and DBP between Alysis-001 and the reference method at baseline and post-treatment. Measurement error was defined as the difference between Alysis-001 and reference BP values (BP_Alysis_ − BP_ref_). Agreement was evaluated using Criterion 1 of the Universal Standard, which requires an absolute value of mean measurement error of ≤5 mmHg and an SD of measurement errors of ≤8 mmHg. For Criterion 2, paired measurement errors were averaged within each participant, and the SD of these participant-level mean errors was required not to exceed the maximum permissible value specified in the Universal Standard for the corresponding mean difference. Both criteria were required to be satisfied for SBP and DBP. Subgroup analyses of tracking errors were performed according to antihypertensive drug, BMI, and screening SBP. Ambulatory secondary outcomes included agreement between Alysis-001 and reference ABPM in treatment-induced changes in 24-hour mean BP, absolute BP values at each assessment, and treatment-induced changes in awake and asleep mean BP. Subgroup analyses were also performed according to antihypertensive drug, BMI, and screening SBP.

### Statistical analysis

#### Treatment-change and agreement analyses

For both office and 24-hour ambulatory analyses, treatment-induced BP changes were calculated as BP at Visit 4 minus BP at Visit 2. Tracking error was defined as the difference in treatment-induced BP changes between Alysis-001 and the reference method, calculated as the Alysis-001 change minus the reference-method change, separately for SBP and DBP. Agreement was assessed using the mean tracking error and its standard deviation (SD), Bland–Altman 95% limits of agreement, Pearson correlation coefficients, and single-measure absolute-agreement intraclass correlation coefficients [ICC(A,1)], where applicable. Agreement in absolute BP values at each visit was also evaluated as a complementary analysis. Measurement error was defined as the difference in absolute BP between Alysis-001 and the reference method, calculated as the Alysis-001 BP minus the reference BP. No missing-value imputation was performed; each analysis included participants with the measurements required for the corresponding endpoint.

#### Exploratory subgroup analyses

Exploratory subgroup analyses were conducted according to assigned treatment (amlodipine or indapamide), body mass index (<25 or ≥25 kg/m²), and screening systolic blood pressure (<150 or ≥150 mmHg). Within each subgroup, treatment-induced BP changes measured by the reference method and Alysis-001, as well as the corresponding tracking errors, were summarised. Potential heterogeneity in tracking errors across subgroups was explored using a linear regression model in which tracking error was the dependent variable and the two-category subgroup indicator was the independent variable. The resulting P values were interpreted as exploratory.

#### Exploratory analyses of temporal blood pressure profiles

Additional exploratory analyses were performed among the 52 participants included in the ABPM analysis set to examine the agreement between Alysis-001 and reference ABPM in temporal BP patterns and treatment-induced changes. Valid reference ABPM readings and Alysis-001 measurements aggregated into 30-minute intervals were further summarised into hourly mean SBP and DBP values for each participant, visit, and device. Hourly BPs were obtained by averaging these participant-level values, giving equal weight to each participant.

Treatment-induced changes in hourly BP were calculated as post-treatment (Visit 4) minus pre-treatment (Visit 2) values for each participant and device. Device differences in treatment-induced changes were defined as the change measured by Alysis-001 minus that measured by reference ABPM. These differences were summarised as means and SDs for each clock-hour interval. Analyses of treatment-induced changes were restricted to participants with available measurements at both visits for the corresponding hour and device, and device-difference analyses additionally required data from both devices.

All temporal analyses were descriptive and exploratory. The number of participants contributing to each hourly estimate was reported, and no imputation was performed for unavailable hourly measurements.

## Results

### Comparison Between Alysis-001 and Office Auscultatory BP Measurements Participant flow and characteristics

A total of 80 participants provided informed consent. Two participants were excluded because they did not receive the study medication, and the remaining 78 participants constituted the SAS. Seven participants with no evaluable paired BP measurements at one or both assessments, including those who requested discontinuation during the measurement procedure, were excluded from the EAS, which comprised the remaining 71 participants. For the primary analysis, 53 participants who met the prespecified inter-observer agreement criteria were included in the QAS (Figure 1B).

Baseline characteristics of the EAS and QAS are summarised in Table 1. The QAS met all ESH Treatment Test sample requirements, including at least 35 participants, ≥30% of each sex, ≥35% assigned to diuretic treatment, and ≥35% assigned to long-acting dihydropyridine calcium channel blocker treatment. The EAS also met these requirements, except that the proportion of women (25.4%) was below 30%. The proportions of participants with an SBP reduction of ≥10 mmHg and a DBP reduction of ≥5 mmHg were 66.0% and 67.9%, respectively, in the QAS, thereby also fulfilling the ESH requirement for the distribution of treatment-induced BP reductions.

**Table 1.** Baseline characteristics by analysis set.

|  | Office BP |  | ABPM |
|  | Evaluable Analysis Set<br>(n = 71) | Quality-assured Analysis Set<br>(n = 53) | ABPM Analysis Set<br>(n = 52) |
|---|---|---|---|
| Age, years | 56.6 ± 7.6 | 57.4 ± 7.7 | 56.7 ± 7.1 |
| Female (%) | 18 (25.4) | 16 (30.2) | 14 (26.9) |
| Screening SBP, mmHg | 148.7 ± 5.6 | 149.1 ± 5.8 | 147.8 ± 5.5 |
| Screening DBP, mmHg | 96.3 ± 8.2 | 96.2 ± 9.0 | 96.3 ± 7.9 |
| Treatment |  |  |  |
| Amlodipine (%) | 35 (49.3) | 26 (49.1) | 28 (53.8) |
| Indapamide (%) | 36 (50.7) | 27 (50.9) | 24 (46.2) |
| BMI, kg/m2 | 26.4 ± 3.8 | 26.2 ± 3.8 | 26.3 ± 3.6 |
| BMI <25 | 23 (32.3) | 19 (35.8) | 18 (34.6) |
| BMI ≥25 | 48 (67.6) | 34 (64.2) | 34 (65.4) |
| Circumference |  |  |  |
| Upper arm, cm | 28.4 ± 3.1 | 28.2 ± 3.2 | 28.2 ± 3.0 |
| Wrist, cm | 17.0 ± 1.4 | 16.9 ± 1.5 | 17.1 ± 1.3 |

Data are presented as mean ± standard deviation or n (%).
Abbreviations: BP, blood pressure; ABPM, ambulatory blood pressure monitoring; EAS, evaluable analysis set; QAS, quality-assured analysis set; SBP, systolic blood pressure; DBP, diastolic blood pressure; BMI, body mass index.

### Agreement in treatment-induced BP changes

The primary endpoint was evaluated in the QAS. Treatment-induced BP changes measured by reference auscultation (ΔBP_ref_) were –17.0 ± 14.6/–10.4 ± 9.2 mmHg for SBP/DBP, whereas those estimated by Alysis-001 (ΔBP_Alysis_) were –16.4 ± 14.5/–10.1 ± 8.6 mmHg, respectively. The mean ± SD tracking errors were 0.66 ± 4.12 mmHg for SBP and 0.29 ± 3.70 mmHg for DBP. For both SBP and DBP, the absolute values of the mean tracking errors were ≤5 mmHg and the SDs of the tracking errors were ≤8 mmHg, meeting the prespecified criteria for mean tracking error and SD. Similar results were observed in the EAS, with mean ± SD tracking errors of 1.73 ± 6.77 mmHg for SBP and 0.33 ± 5.41 mmHg for DBP (Table 2).

**Table 2.**
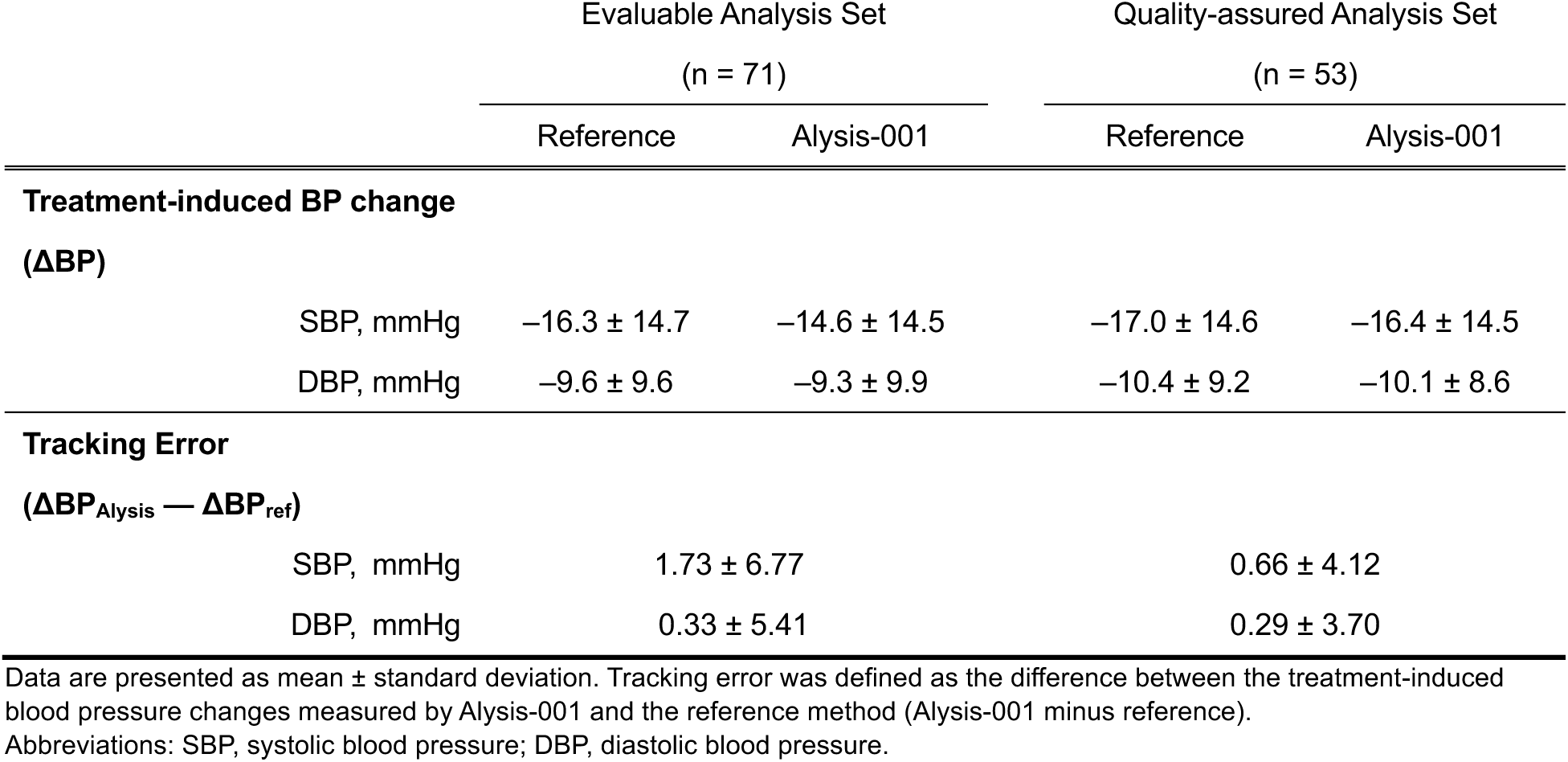
Agreement between Alysis-001 and reference auscultatory measurements in tracking treatment-induced office BP changes.

Bland–Altman analysis showed no significant proportional bias for either SBP or DBP (Figure 2A, C). Scatter plots demonstrated strong linear correlations between the two methods, with Pearson correlation coefficients of 0.960 for SBP and 0.915 for DBP, both exceeding the prespecified acceptability threshold of 0.70 (Figure 2B, D). Thus, all three prespecified acceptability criteria were met for both SBP and DBP.

**Figure 2.**
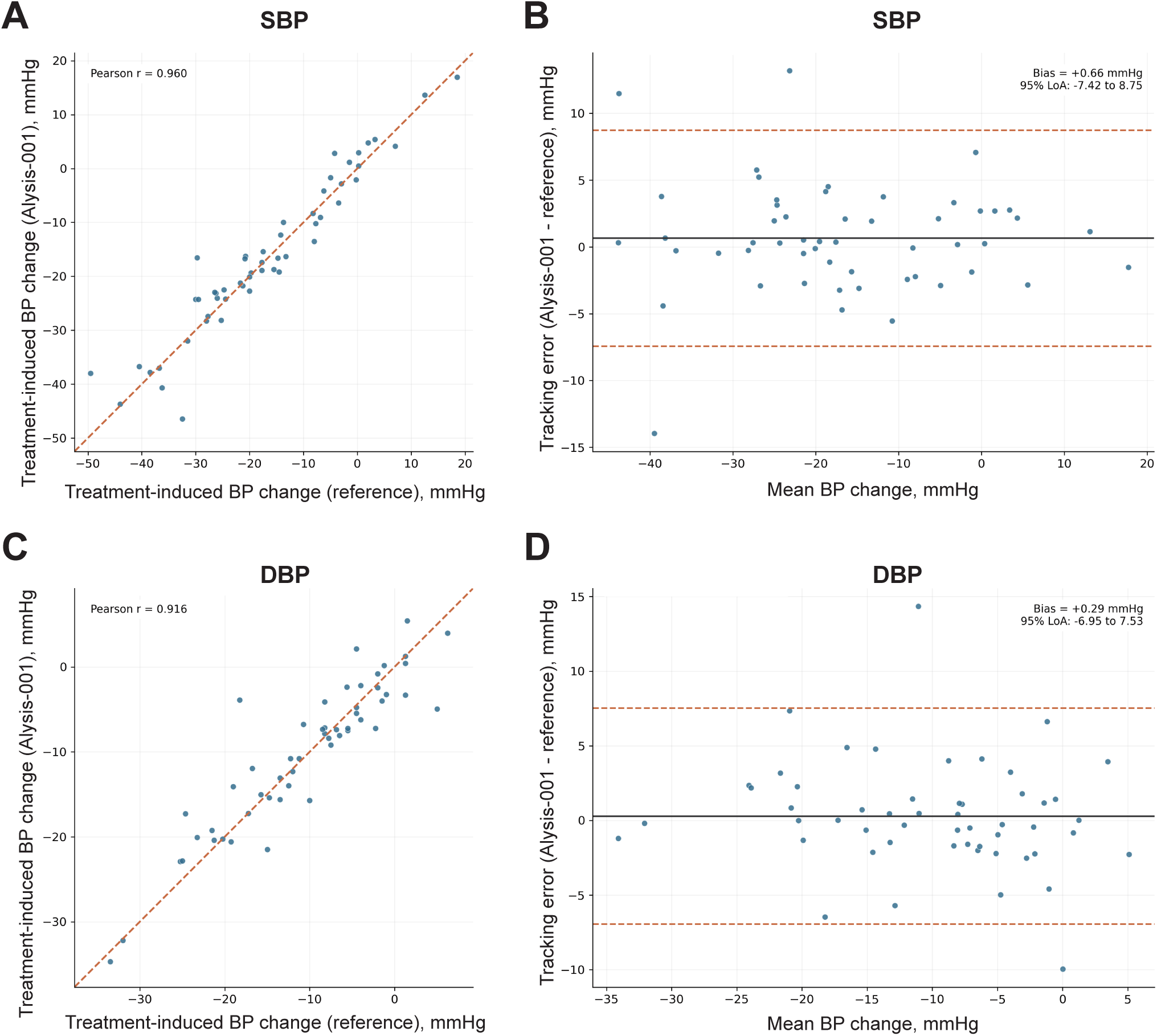
Agreement in treatment-induced blood pressure changes. **A, C.** Bland–Altman plots showing the differences in treatment-induced blood pressure changes between Alysis-001 and reference auscultation for systolic (A) and diastolic (C) blood pressure. **B, D.** Scatter plots showing treatment-induced blood pressure changes measured by Alysis-001 and reference auscultation for systolic (B) and diastolic (D) blood pressure.

### Agreement in absolute BP before and after treatment

As a secondary analysis, agreement between Alysis-001 and reference auscultatory BP measurements was assessed separately before and after treatment in the QAS. Before treatment, the mean ± SD measurement errors were 1.08 ± 4.20 mmHg for SBP and 0.23 ± 3.98 mmHg for DBP, with corresponding Pearson correlation coefficients of 0.955 and 0.954, respectively. After treatment, the mean ± SD measurement errors were 1.75 ± 4.68 mmHg for SBP and 0.52 ± 4.07 mmHg for DBP, with corresponding Pearson correlation coefficients of 0.914 and 0.945, respectively (Table 3). For both SBP and DBP, the mean measurement errors and their SDs met the thresholds specified by Universal Standard Criterion 1 (absolute mean difference ≤5 mmHg and SD ≤8 mmHg) both before and after treatment.^21^

**Table 3.** Agreement in absolute office blood pressure between Alysis-001 and reference auscultation before and after treatment in the quality-assured analysis set.

|  | Pre-treatment |  | Post-treatment |  |
|  | Reference | Alysis-001 | Reference | Alysis-001 |
|---|---|---|---|---|
| **SBP** | 134.5 ± 14.1 | 135.6 ± 13.2 | 117.5 ± 11.1 | 119.3 ± 11.4 |
| Measurement error, mmHg | 1.08 ± 4.20 |  | 1.75 ± 4.68 |  |
| 95% LoA, mmHg | –7.14 to 9.31 |  | –7.42 to 10.91 |  |
| Peason r (95% CI) | 0.955 (0.923 to 0.974) |  | 0.914 (0.854 to 0.949) |  |
| ICC (95% CI) | 0.951 (0.915 to 0.972) |  | 0.904 (0.827 to 0.946) |  |
| **DBP** | 87.6 ± 12.9 | 87.8 ± 11.2 | 77.2 ± 11.6 | 77.7 ± 9.5 |
| Measurement error, mmHg | 0.23 ± 3.98 |  | 0.52 ± 4.07 |  |
| 95% LoA, mmHg | –7.58 to 8.03 |  | –7.47 to 8.50 |  |
| Peason r (95% CI) | 0.954 (0.921 to 0.973) |  | 0.945 (0.906 to 0.968) |  |
| ICC (95% CI) | 0.946 (0.909 to 0.969) |  | 0.926 (0.876 to 0.957) |  |

Data are presented as mean ± standard deviation. Measurement error was defined as the difference in blood pressure measurements between Alysis-001 and the reference method (Alysis-001 minus reference).
Abbreviations: LoA, limits of agreement; CI, confidence interval; ICC, interclass correlation coefficient; SBP, systolic blood pressure; DBP, diastolic blood pressure.

### Between-participant variability in measurement error

As a supplementary analysis, between-participant variability in measurement errors was assessed using participant-level mean measurement errors calculated from paired measurements. Before treatment, the participant-level mean measurement errors were 0.84 ± 4.11 mmHg for SBP and 0.44 ± 3.70 mmHg for DBP, with SDs below the corresponding Universal Standard Criterion 2 limits of 6.89 and 6.93 mmHg, respectively. After treatment, the corresponding values were 1.12 ± 4.29 mmHg for SBP and 0.46 ± 3.35 mmHg for DBP, respectively, with SDs also below the respective limits of 6.86 and 6.92 mmHg. Thus, the between-participant SDs of measurement errors satisfied Universal Standard Criterion 2 for both SBP and DBP before and after treatment.

### Comparison between Alysis-001 and conventional ABPM

#### Participant flow

Among the 78 participants in the safety analysis set, 12 were excluded because paired recordings were unavailable at one or both assessments, primarily due to participants removing one or both measurement devices. A further 14 participants were excluded because they did not meet the prespecified ABPM quality criteria described above. Consequently, the remaining 52 participants constituted the ABPM analysis set (Figure 1B). Baseline characteristics of the ABPM analysis set are summarised in Table 1.

#### Agreement in treatment-induced BP changes

The treatment-induced changes in 24-hour SBP were −16.4 ± 10.8 mmHg with reference ABPM and −16.6 ± 11.4 mmHg with Alysis-001. The mean ± SD tracking error was −0.26 ± 2.67 mmHg, with Bland–Altman 95% limits of agreement of −5.49 to 4.96 mmHg, a Pearson correlation coefficient of 0.972, and an ICC of 0.971 (95% confidence interval [CI], 0.951–0.983). The corresponding changes in 24-hour DBP were −10.0 ± 6.3 mmHg with reference ABPM and −10.0 ± 7.3 mmHg with Alysis-001. The mean ± SD tracking error was −0.01 ± 2.14 mmHg, with 95% limits of agreement of −4.20 to 4.18 mmHg, a Pearson correlation coefficient of 0.961, and an ICC of 0.952 (95% CI, 0.918–0.972) (Table 4).

**Table 4.** Agreement between Alysis-001 and reference ambulatory blood pressure monitoring in tracking treatment-induced changes in 24-hour mean BP.

|  | Reference ABPM | Alysis-001 |
|---|---|---|
| **24-hour** |  |  |
| **Treatment-induced BP change** |  |  |
| SBP, mmHg | –16.4 ± 10.8 | –16.6 ± 11.4 |
| DBP, mmHg | –10.0 ± 6.3 | –10.0 ± 7.3 |
| **Device-Reference agreement** |  |  |
| **SBP** |  |  |
| Tracking error, mmHg | –0.26 ± 2.67 |  |
| 95% LoA, mmHg | –5.49 to 4.96 |  |
| Peason r (95% CI) | 0.972 |  |
| ICC (95% CI) | 0.971 (0.951–0.983) |  |
| **DBP** |  |  |
| Tracking error, mmHg | –0.01 ± 2.14 |  |
| 95% LoA, mmHg | –4.20 to 4.18 |  |
| Peason r (95% CI) | 0.961 |  |
| ICC (95% CI) | 0.952 (0.918–0.972) |  |

Data are presented as mean ± standard deviation. Tracking error was defined as the difference between the treatment-induced blood pressure changes measured by Alysis-001 and the reference method (Alysis-001 minus reference).
Abbreviations: LoA, limits of agreement; CI, confidence interval; ICC, interclass correlation coefficient; SBP, systolic blood pressure; DBP, diastolic blood pressure.

#### Awake and asleep analyses

In supportive analyses of awake BP, the mean ± SD tracking errors were −0.68 ± 3.48 mmHg for SBP and −0.11 ± 2.69 mmHg for DBP; the corresponding ICCs were 0.959 (95% CI, 0.931–0.977) and 0.935 (95% CI, 0.889–0.962). For asleep BP, the mean ± SD tracking errors were −0.07 ± 3.43 mmHg for SBP and −0.13 ± 2.24 mmHg for DBP, with ICCs of 0.967 (95% CI, 0.943–0.981) and 0.962 (95% CI, 0.936–0.978), respectively. Agreement in absolute BP at baseline and after treatment was additionally assessed for 24-hour, awake, and asleep BP using the same 52 participants (Supplementary Table 1).

#### Agreement in absolute BP measurements across 24-hour, awake, and asleep periods

Before treatment, the mean 24-hour SBP/DBP values estimated by Alysis-001 were 149.3 ± 14.1/95.4 ± 9.3 mmHg, compared with 149.0 ± 13.3/95.4 ± 8.9 mmHg obtained by reference ABPM. The mean ± SD measurement errors were 0.32 ± 2.62 and −0.06 ± 1.87 mmHg for SBP and DBP, respectively. After treatment, the mean 24-hour SBP/DBP values estimated by Alysis-001 were 132.6 ± 12.8/85.4 ± 8.8 mmHg, compared with 132.6 ± 12.5/85.4 ± 8.4 mmHg obtained by reference ABPM. The mean ± SD measurement errors were 0.05 ± 1.60 and −0.07 ± 1.25 mmHg for SBP and DBP, respectively. The mean measurement errors and their SDs met the numerical thresholds specified by Universal Standard Criterion 1 (mean difference within ±5 mmHg and SD ≤8 mmHg).^21^ The corresponding measurement errors and their SDs for awake and asleep mean BP were also within these thresholds (Supplementary Table 1).

#### Exploratory analyses of temporal blood pressure profiles

In the exploratory analyses of the 52 participants included in the ABPM analysis set, Alysis-001 closely tracked the hourly BP profiles obtained by reference ABPM, both before and after treatment (Supplementary Figure 2). Alysis-001 also showed temporal patterns of treatment-induced changes in SBP and DBP similar to those observed with reference ABPM, with no particular hourly interval showing a marked discrepancy between the two devices (Supplementary Figure 3). Although no formal statistical comparisons were performed, these descriptive findings suggest that Alysis-001 captured temporal BP patterns and treatment-induced changes in a manner consistent with reference ABPM.

#### Exploratory subgroup analyses

Exploratory subgroup analyses were performed in three analysis sets: the office EAS (n = 71), the QAS (n = 53), and the 24-hour ABPM analysis set (n = 52). The treatment, body mass index, and screening systolic BP subgroup categories were complete in all three sets. Across the 18 exploratory tests of subgroup heterogeneity, all P values exceeded 0.05, providing no statistically significant evidence of heterogeneity in tracking errors across subgroups (Supplementary Tables 2 and 3).

## Discussion

### Key findings

In this prospective validation study with randomised treatment assignment, Alysis-001 tracked antihypertensive treatment-induced BP changes with small mean tracking errors and corresponding SDs relative to dual-observer auscultation in both the QAS and the broader EAS. Treatment-induced changes in 24-hour, awake, and asleep mean BP also showed good agreement with reference ABPM. To our knowledge, this is the first clinical study to demonstrate the ability of a cuffless BP estimation algorithm that does not require individual cuff-based calibration to track treatment-induced BP changes against both dual-observer auscultation and reference ABPM. These findings support the potential of Alysis-001 for longitudinal assessment of treatment response in clinical settings.

### Performance across antihypertensive drug classes

A diuretic and a long-acting dihydropyridine calcium channel blocker reduce BP through different pharmacological mechanisms—a reduction in circulating volume and vasodilation, respectively—and may therefore differentially affect PPG waveforms. This provides a rationale for including both drug classes in the ESH Treatment Test. In the present study, tracking errors were comparable between the amlodipine and indapamide groups in analyses using both office auscultatory BP and reference ABPM. Randomised treatment assignment minimised potential confounding associated with treatment selection. However, the absence of detected between-treatment differences does not establish equivalent measurement performance across drug classes or exclude pharmacological effects on BP estimation.

### Compliance with ESH criteria

The present study was designed in accordance with the ESH validation protocol for cuffless BP devices.^18^ The study population in the QAS met the specified requirements for sample size, age, sex distribution, allocation to the two antihypertensive drug classes, and distribution of treatment-induced BP reductions. The measurement procedures also followed the recommended procedures for the Treatment Test. Although the ESH protocol specifies a treatment duration of “usually 1–4 weeks,” we prespecified a 5-week treatment period to ensure sufficient BP reduction. We reported the recommended outcomes, including reference BP values before and after treatment (mean ± SD), Bland–Altman plots, and correlation plots comparing treatment-induced BP changes between Alysis-001 and the reference method. Alysis-001 also met the prespecified acceptance thresholds for mean tracking error and SD, based on the criteria of the Universal Standard.^21^ Taken together, these findings indicate that Alysis-001 met the ESH-recommended Treatment Test criteria, with a prespecified extension of the treatment period.

### Interpreting the variability in device-reference differences

Variability in reference BP measurements is an important consideration when evaluating the accuracy of devices. Palatini et al. noted that the SD of measurement errors reflects not only errors associated with the test device but also reference measurement error and physiological BP variability.^25^ To minimise reference measurement variability, appropriate cuff selection, adequate observer training, and sufficient habituation to the measurement environment are required. These factors were carefully addressed in the present study.

However, unusually small SDs of device-reference differences also warrant careful interpretation. Takahashi et al. noted that the SD values in most BP validation studies are approximately 5–8 mmHg, reflecting inherent variability, whereas values <4 mmHg may require careful consideration of factors such as data selection, protocol adherence, and analytical methods.^26^ In the present study, post-treatment SDs of the measurement errors were 4.68 mmHg for SBP and 4.07 mmHg for DBP in the QAS. Although these values remained above 4 mmHg, their relatively small magnitude should be interpreted in the context of the predefined selection criteria, including the restricted range of baseline BP and body size.

### Comparison with previous studies of cuffless BP devices

Previous studies of cuffless BP devices have generally shown relatively good agreement with reference methods under static conditions; however, concerns remain regarding their ability to accurately track BP changes during prolonged monitoring or when BP deviates from the initial calibration value.^27–29^ These limitations prompted the ESH to propose dedicated validation procedures for cuffless BP devices under clinically relevant dynamic conditions, including awake/asleep transitions, antihypertensive treatment, and exercise. Nevertheless, relatively few studies have evaluated cuffless BP devices according to these specific recommendations. We previously demonstrated that Alysis-001 satisfied the ESH Awake/Asleep Test criteria, showing agreement with reference ABPM in tracking awake-to-asleep BP changes.^19^ We have also shown that Alysis-001 met the ESH Static Test criteria for absolute BP accuracy at rest (Shimizu et al., under revision). Similar performance in the Awake/Asleep Test has been reported for a ring-type device, further supporting the feasibility of cuffless monitoring for tracking physiologically induced BP changes.^29^ Qiu et al. performed a comprehensive validation of a PPG-based cuffless BP device with a wrist-mounted unit and a finger-worn sensor according to the ESH recommendations, including the Treatment Test. Their study demonstrated that post-treatment BP measurements satisfied Criterion 1 of the Universal Standard.^30^ The present study complements these findings by directly evaluating agreement in treatment-induced BP changes, comparing pre- to post-treatment BP changes estimated by Alysis-001 with those measured by dual-observer auscultation and ABPM. Importantly, whereas the other cuffless devices evaluated in these previous studies required individual reference BP calibration, Alysis-001 does not require individual cuff-based calibration.

### Clinical implications

For hypertension management, the potential value of cuffless monitoring lies in combining reduced measurement burden with more detailed longitudinal BP profiles.^10,11^ Accurate assessment of treatment response is necessary for this application. Importantly, Alysis-001 tracked treatment-induced BP changes without requiring individual cuff-based calibration at either assessment. This feature could simplify repeated assessment during treatment adjustment by eliminating the need for a participant-specific cuff-based reference value.

Together with our previous findings on awake-to-asleep BP changes,^19^ the present results support the potential of cuffless BP monitoring for longitudinal assessment of treatment response across awake and asleep periods. More frequent sampling could better characterise the timing and duration of BP lowering, while monitoring across multiple days and nights could help determine the consistency of treatment response.^10,12^ However, the present study assessed BP changes between pre- and post-treatment assessments and did not evaluate the incremental clinical benefit of more frequent or prolonged monitoring. Because a reference cuff was also worn during ambulatory assessment, the potential benefits of cuff-free monitoring in reducing sleep disturbance and measurement burden were not evaluated.

## Limitations

Several limitations should be considered. First, the study population was modest in size and was recruited from two centres. Screening SBP was restricted to 140–159 mmHg, and wrist and upper-arm circumference criteria further limited the range of participants evaluated. Therefore, the findings may not be generalisable to individuals with normotension or more severe hypertension, or to the broader range of body sizes, ages, and comorbidities encountered in clinical practice.

Second, missing recordings and the additional measurement quality criteria for the office QAS may have introduced selection bias. In particular, the QAS required a minimum number of valid measurement pairs, which may have preferentially included participants with more stable BP or those in whom reliable reference measurements could be more readily obtained. Although the tracking errors observed in the EAS also met the thresholds of the Universal Standard, these analyses cannot establish measurement performance in participants for whom valid recordings were unavailable.

Third, the study population was ethnically homogeneous and recruited exclusively in Japan, which may limit the generalisability of the findings to other populations. Further validation in populations with diverse ethnic backgrounds and a broader range of skin pigmentation is warranted, particularly given the use of optical signals for cuffless BP estimation.

Fourth, the study was open-label with respect to antihypertensive treatment. However, reference BP observers were blinded to treatment allocation, Alysis-001 estimates, and each other’s readings, reducing the potential for observer-related measurement bias.

Fifth, follow-up was limited to a single treatment interval, and the study was designed to assess agreement in treatment-induced BP changes rather than beat-to-beat accuracy, long-term measurement stability, or clinical outcomes associated with cuffless BP-guided treatment.

Finally, although Alysis-001 demonstrated close agreement with ABPM reference values in the present study, whether comparable tracking performance can be achieved in routine clinical practice remains to be established. Averaging multiple BP measurements may have reduced the effects of random measurement errors, and the close agreement observed for averaged BP values does not necessarily imply comparable accuracy at the level of individual measurements. Although the temporal BP profiles presented in this study provide additional descriptive evidence of agreement between the two measurement methods, no formal statistical assessment of agreement between these profiles was performed. Further validation across a wider range of clinical centres and under routine clinical conditions is warranted to establish the clinical utility of Alysis-001.

## Future perspectives

Further studies should determine whether cuffless treatment-response monitoring provides clinically meaningful information beyond conventional BP measurement schedules. Implementation studies are needed to evaluate its integration into treatment decisions and clinical workflows, long-term usability, patient-reported burden, and effects on sleep. Ultimately, pragmatic studies should determine whether cuffless BP-guided management improves sustained BP control and cardiovascular outcomes.

## Conclusions

Alysis-001 tracked treatment-induced changes in SBP and DBP with good agreement with dual-observer auscultation and 24-hour ABPM during treatment with two antihypertensive drug classes with distinct mechanisms of action. These findings extend previous evidence of awake-to-asleep BP tracking and demonstrate the ability of Alysis-001 to track clinically relevant BP changes without individual cuff-based calibration. Further studies are warranted to establish its performance in broader populations and its clinical utility for longitudinal assessment of antihypertensive treatment response.

## Data Availability

The data supporting the findings of this study are not publicly available because of ethical and privacy restrictions but may be available from the corresponding author subject to institutional approval.

## Author contributions

A. Hara: Project Administration, Conceptualisation, Investigation, Data Curation, Visualisation, Writing – Original Draft, Writing – Review & Editing. A. Hirayama: Conceptualisation, Formal Analysis, Writing – Original Draft, Writing – Review & Editing. K.S.: Methodology, Resources, Software, Writing – Original Draft, Writing – Review & Editing. H.N.: Investigation, Data Curation. T.U., S.T., S.M., S.B., T.F., K.H., H.K., Y.T., and Y.I.: Investigation. H.R: Supervision, Writing – Review & Editing. R.K.: Conceptualisation, Formal Analysis, Writing – Review & Editing. K.Y.: Project Administration, Supervision, Funding Acquisition, Conceptualisation, Writing – Review & Editing. All authors reviewed and approved the final manuscript.

## Acknowledgements

The authors thank Niki Agata for coordinating research meetings and facilitating communication and administrative coordination among the institution. We also thank clinical staff involved in participant recruitment and data collection.

---

**Supplementary Figure 1.**
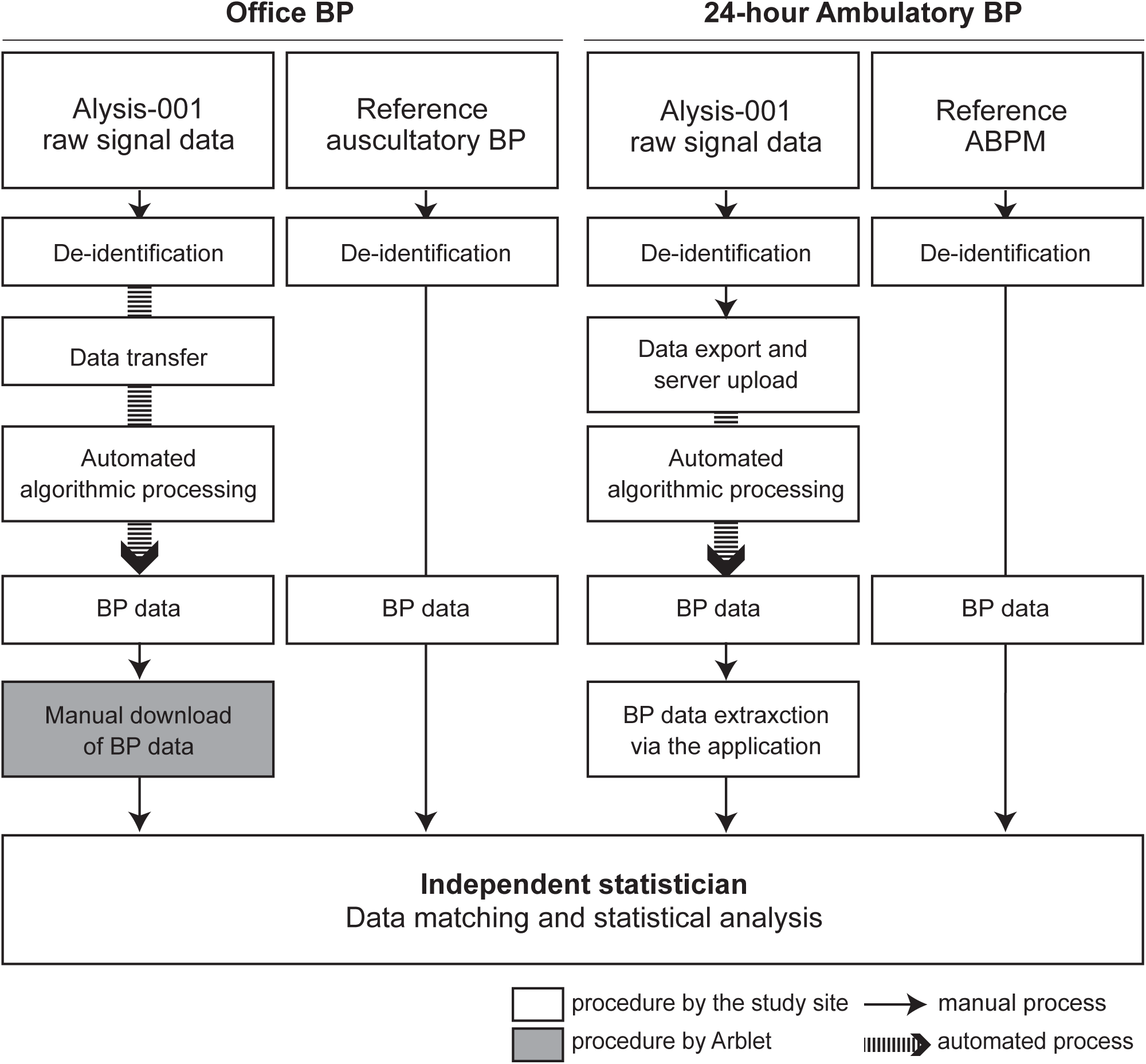
Data transfer workflow ensuring data transparency. Office Alysis-001 measurements, reference auscultatory measurements, ambulatory blood pressure monitoring (ABPM) measurements, and ambulatory Alysis-001 measurements were independently transferred to the statistician after pseudonymisation. The conversion of raw Alysis-001 data into blood pressure values was performed automatically. Only the statistician could match data across the different sources. Arblet Inc. was involved only in exporting blood pressure measurements from the server (gray box).

**Supplementary Figure 2.**
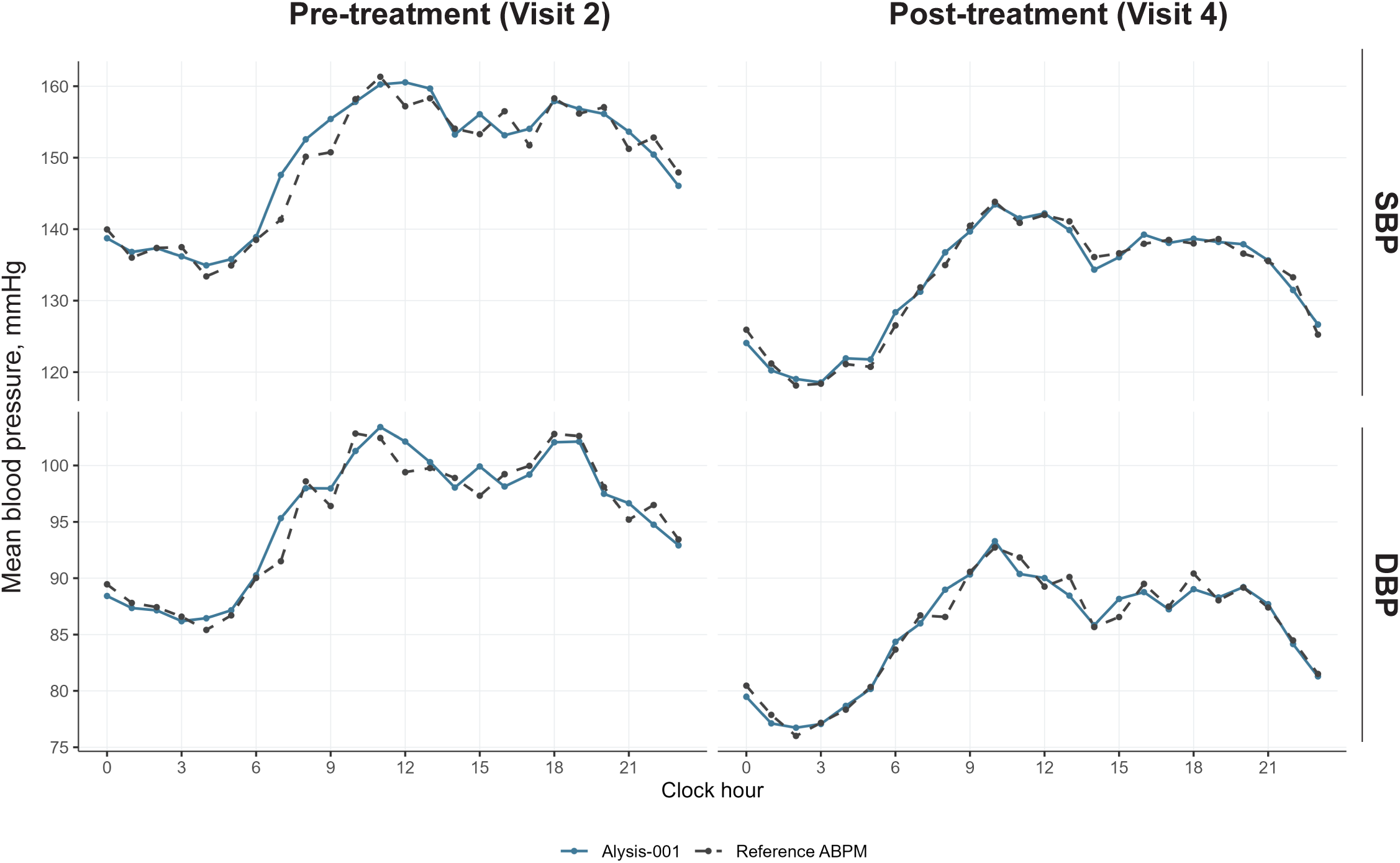
Hourly blood pressure profiles before and after treatment. The line plots show hourly mean systolic blood pressure (SBP) and diastolic blood pressure (DBP) measured by reference ABPM (black lines) and Alysis-001 (blue lines) in the 52 participants included in the ABPM analysis set. The left and right columns show 24-hour BP profiles before and after treatment, respectively.

**Supplementary Figure 3.**
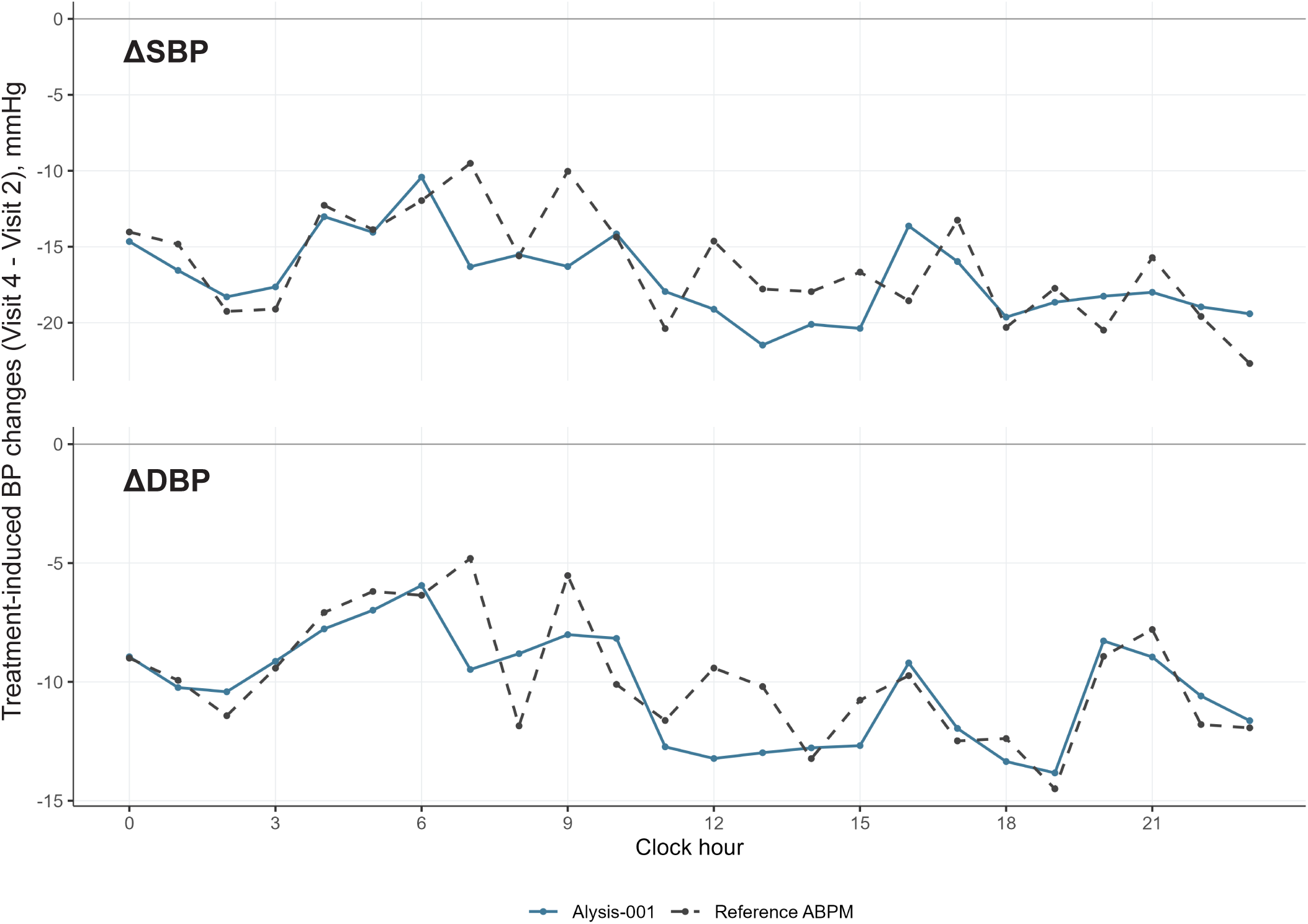
Hourly treatment-induced blood pressure changes. The line plots show hourly mean treatment-induced changes in systolic blood pressure (SBP) and diastolic blood pressure (DBP) assessed by reference ABPM (black lines) and Alysis-001 (blue lines) in the 52 participants included in the ABPM analysis set.

**Supplementary Table 1.** Agreement in absolute blood pressure between Alysis-001 and reference ambulatory blood pressure monitoring across 24-hour, awake, and asleep periods before and after treatment.

|  | ABPM Analysis Set (n = 52) |  |  |  |
|  | Pre-treatment |  | Post-treatment |  |
|  | Reference ABPM | Alysis-001 | Reference ABPM | Alysis-001 |
|---|---|---|---|---|
| **24-hour** |  |  |  |  |
| **SBP** | 149.0 ± 13.3 | 149.3 ± 14.1 | 132.6 ± 12.5 | 132.6 ± 12.8 |
| Measurement error, mmHg | 0.32 ± 2.62 |  | 0.05 ± 1.60 |  |
| 95% LoA, mmHg | –4.81 to 5.45 |  | –3.08 to 3.19 |  |
| Peason r (95% CI) | 0.983 (0.971–0.990) |  | 0.992 (0.987–0.996) |  |
| ICC (95% CI) | 0.982 (0.969–0.989) |  | 0.992 (0.986–0.995) |  |
| **DBP** | 95.4 ± 8.9 | 95.4 ± 9.3 | 85.4 ± 8.4 | 85.4 ± 8.8 |
| Measurement error, mmHg | –0.06 ± 1.87 |  | –0.07 ± 1.25 |  |
| 95% LoA, mmHg | –3.73 to 3.62 |  | –2.52 to 2.39 |  |
| Peason r (95% CI) | 0.980 (0.966–0.989) |  | 0.991 (0.984–0.995) |  |
| ICC (95% CI) | 0.979 (0.964–0.988) |  | 0.990 (0.982–0.994) |  |
| **Awake** |  |  |  |  |
| **SBP** | 155.1 ± 13.5 | 155.9 ± 14.3 | 138.1 ± 13.1 | 138.1 ± 13.1 |
| Measurement error, mmHg | 0.71 ± 3.62 |  | 0.03 ± 2.73 |  |
| 95% LoA, mmHg | –6.39 to 7.82 |  | –5.32 to 5.39 |  |
| Peason r (95% CI) | 0.968 (0.944–0.981) |  | 0.978 (0.962–0.988) |  |
| ICC (95% CI) | 0.965 (0.941–0.980) |  | 0.979 (0.963–0.988) |  |
| **DBP** | 99.5 ± 8.4 | 99.6 ± 9.2 | 88.6 ± 8.8 | 88.6 ± 9.1 |
| Measurement error, mmHg | 0.06 ± 2.48 |  | –0.05 ± 1.95 |  |
| 95% LoA, mmHg | –4.80 to 4.92 |  | –3.87 to 3.77 |  |
| Peason r (95% CI) | 0.964 (0.938–0.979) |  | 0.977 (0.959–0.987) |  |
| ICC (95% CI) | 0.961 (0.933–0.978) |  | 0.977 (0.960–0.987) |  |
| **Asleep** |  |  |  |  |
| **SBP** | 136.0 ± 15.7 | 136.2 ± 15.3 | 120.9 ± 13.7 | 121.1 ± 14.0 |
| Measurement error, mmHg | 0.19 ± 2.63 |  | 0.12 ± 2.21 |  |
| 95% LoA, mmHg | –4.97 to 5.35 |  | –4.22 to 4.46 |  |
| Peason r (95% CI) | 0.986 (0.975–0.992) |  | 0.988 (0.978–0.993) |  |
| ICC (95% CI) | 0.986 (0.975–0.992) |  | 0.988 (0.978–0.993) |  |
| **DBP** | 86.9 ± 11.0 | 87.0 ± 10.5 | 78.5 ± 9.2 | 78.5 ± 9.5 |
| Measurement error, mmHg | +0.07 ± 1.49 |  | –0.07 ± 1.58 |  |
| 95% LoA, mmHg | –2.86 to 2.99 |  | –3.17 to 3.03 |  |
| Peason r (95% CI) | 0.991 (0.985–0.995) |  | 0.986 (0.976–0.992) |  |
| ICC (95% CI) | 0.990 (0.984–0.995) |  | 0.986 (0.976–0.992) |  |

Data are presented as mean ± standard deviation. Measurement error was defined as the difference in blood pressure measurements between Alysis-001 and the reference method (Alysis-001 minus reference).
Abbreviations: ABPM, ambulatory blood pressure monitoring; LoA, limits of agreement; CI, confidence interval; ICC, interclass correlation coefficient; SBP, systolic blood pressure; DBP, diastolic blood pressure.

**Supplementary Table 2.** Exploratory subgroup analyses of tracking errors in office blood pressure measurements.

|  | Evaluable Analysis Set<br>(n = 71) |  | Quality-assured Analysis Set<br>(n = 53) |  |
|---|---|---|---|---|
| **Subgroup** |  |  |  |  |
| **Treatment** | Amlodipine<br>(n = 35) | Indapamide<br>(n = 36) | Amlodipine<br>(n = 26) | Indapamide<br>(n = 27) |
| **Tracking error** |  |  |  |  |
| SBP, mmHg | 1.59 ± 8.27 | 1.86 ± 5.00 | –0.17 ± 4.47 | 1.46 ± 3.67 |
| DBP, mmHg | 1.11 ± 6.07 | –0.43 ± 4.63 | 0.09 ± 3.60 | 0.48 ± 3.84 |
| **BMI, kg/m<sup>2</sup>** | BMI <25<br>(n = 23) | BMI ≥25<br>(n = 48) | BMI <25<br>(n = 19) | BMI ≥25<br>(n = 34) |
| **Tracking error** |  |  |  |  |
| SBP, mmHg | 1.52 ± 7.01 | 1.83 ± 6.72 | 0.60 ± 3.97 | 0.70 ± 4.27 |
| DBP, mmHg | –0.51 ± 4.36 | 0.73 ± 5.84 | –0.31 ± 3.22 | 0.63 ± 3.94 |
| **Screening SBP, mmHg** | SBP <150<br>(n = 40) | SBP≥150<br>(n = 31) | SBP <150<br>(n = 29) | SBP≥150<br>(n = 24) |
| **Tracking error** |  |  |  |  |
| SBP, mmHg | 1.72 ± 6.54 | 1.74 ± 7.16 | 0.32 ± 3.09 | 1.08 ± 5.15 |
| DBP, mmHg | 0.17 ± 6.16 | 0.54 ± 4.33 | 0.06 ± 4.05 | 0.56 ± 3.27 |

Data are presented as mean ± standard deviation. Tracking error was defined as the difference between the treatment-induced blood pressure changes measured by Alysis-001 and the reference method (Alysis-001 minus reference).
Abbreviations: SBP, systolic blood pressure; DBP, diastolic blood pressure; BMI, body mass index.

**Supplementary Table 3.** Exploratory subgroup analyses of tracking errors in 24-hour mean ambulatory blood pressure.

|  | ABPM Analysis Set<br>(n = 52) |  |
|---|---|---|
| **Subgroup** |  |  |
| **Treatment** | Amlodipine<br>(n = 28) | Indapamide<br>(n = 24) |
| **Tracking error** |  |  |
| SBP, mmHg | -0.64 ± 2.48 | +0.17 ± 2.86 |
| DBP, mmHg | -0.40 ± 2.00 | +0.44 ± 2.24 |
| **BMI, kg/m<sup>2</sup>** | BMI <25<br>(n = 18) | BMI ≥25<br>(n = 34) |
| **Tracking error** |  |  |
| SBP, mmHg | +0.37 ± 3.00 | -0.60 ± 2.45 |
| DBP, mmHg | +0.60 ± 2.48 | -0.33 ± 1.89 |
| **Screening SBP, mmHg** | SBP <150<br>(n = 32) | SBP≥150<br>(n = 20) |
| **Tracking error** |  |  |
| SBP, mmHg | -0.31 ± 2.92 | -0.19 ± 2.28 |
| DBP, mmHg | -0.33 ± 2.34 | +0.51 ± 1.70 |

Data are presented as mean ± standard deviation. Tracking error was defined as the difference between the treatment-induced blood pressure changes measured by Alysis-001 and the reference method (Alysis-001 minus reference).
Abbreviations: ABPM, ambulatory blood pressure monitoring; SBP, systolic blood pressure; DBP, diastolic blood pressure; BMI, body mass index.

